# Two in five women who lacked privacy to wash and change at home used pads, tampons or menstrual cups: evidence from the 2024 Nigeria Demographic and Health Survey

**DOI:** 10.64898/2026.12.24.26371421

**Authors:** Olayemi Joshua Ibidoja, Samson Bamidele Olorunju, Queen Desmond Atuzie, Gboyega Ajibola, Kayode Raphael Fowobaje

## Abstract

Two in five women who could not wash and change in privacy at home during their last menstrual period had used a pad, tampon or menstrual cup. We examined how often product use and lack of privacy coincided and how much adding privacy changed a product-based indicator. In this cross-sectional analysis of the 2024 Nigeria Demographic and Health Survey, we paired responses from 32,797 women aged 15–49 years. We counted any use of reusable pads, disposable pads, tampons or menstrual cups, including use alongside other materials. Of 1,514 respondents who reported lacking privacy, 650 used at least one of the four products. After survey weighting, this represented 40.0% of women who lacked privacy (95% confidence interval 35.6–44.4%). In the primary comparison across all 32,797 respondents, 44.08% used none of the four products. When we included everyone who lacked privacy, the estimate rose to 45.92%. The same 650 respondents accounted for the increase of 1.84 percentage points (95% cluster bootstrap confidence interval 1.60–2.08). Overall, 4.60% lacked privacy and 2.76% both lacked privacy and used none of the four products. Reporting the four combinations of product use and privacy shows which experiences a single indicator obscures. Neither answer establishes whether women could obtain the materials they preferred.

## Introduction

A woman may use a sanitary pad and still be unable to wash and change in privacy. Menstrual health encompasses physical, mental and social well-being in relation to the menstrual cycle [1]. Women’s accounts of menstruation describe how materials, physical surroundings and social expectations shape their experience [2]. In 12 surveys across ten countries, including surveys in Lagos and Kaduna, Nigeria, Smith and colleagues found that some women who used only pads still reported needing materials, money or access to a vendor [3]. International recommendations for monitoring adolescent girls’ menstrual health distinguish materials from sanitation facilities [4].

Household sanitation measures capture only part of the conditions in which women manage menstruation. In Kaduna State, the type of household sanitation facility was associated with where women managed menstruation but did not distinguish several aspects of their experience, including perceived privacy [5]. Differences in how surveys define practices and experiences also complicate comparisons [6]. Nigerian research has documented difficulties finding privacy to change at school in Badagry [7] and assessed menstrual literacy and practices among girls attending school [8]. The ability to wash and change at home is a separate question, relevant across the reproductive age range.

Nigeria’s 2021 Multiple Indicator Cluster Survey (MICS) reported national and state percentages for use of a broad category of menstrual materials, a private place to wash and change at home, and the combination of both (Table WS.4.1) [9]. The 2024 Nigeria Demographic and Health Survey (NDHS) reported use of individual materials and the proportion of women who could wash and change in privacy and used a material the survey classified as appropriate [10]. Using the same NDHS, Mensah and colleagues examined inequalities in a product-based measure of period poverty [11]. These tabulations leave a specific question open. Among women who could not wash and change in privacy at home, what proportion used a pad, tampon or menstrual cup?

We paired each woman’s answers to examine how much the national percentage changed when lack of privacy was added to non-use of four listed products. This difference was the primary comparison in the analysis plan. We also estimated the share of women who used a listed product among those who lacked privacy. We present this share first because it shows how often a measure based on non-use alone misses women who lack privacy. We examined the same overlap by state and compared our definitions with those of the NDHS report.

## Materials and methods

### Study design and participants

We analysed the individual women’s recode of the 2024 NDHS, a cross-sectional, stratified, multistage household survey conducted from 1 December 2023 to 7 May 2024 in all 36 states and the Federal Capital Territory (FCT) [10]. The file contained 39,050 interviewed women aged 15–49 years. The material-use question applied to women whose most recent period occurred in the preceding year. The next question asked whether they could wash and change in privacy at home during that period. Women who were away from home throughout their last period had a separate response option [10, Appendix E, questions 238–239].

We included all respondents with a yes or no response for each of the ten material categories and a yes or no response about privacy. Reporting both use of a material and use of nothing was a conflict that would exclude the record. We excluded women who were away throughout the period because their answers could not establish privacy at home. We used all eligible records for both measures in the primary comparison, so the survey and these eligibility criteria determined the sample size.

### Measurement and estimands

Interviewers recorded all materials used to collect or absorb menstrual blood during the last period. We defined product use as any report of a reusable sanitary pad, disposable sanitary pad, tampon or menstrual cup (v247a–d). A woman who used a pad and cloth therefore counted as a product user. We classified women who answered no to all four items as using no listed product. They could have reported cloth, toilet paper, cotton wool, underwear only, another material or nothing (v247e–h, v247x and v247y). We tabulated use of nothing separately. Mixed use meant using a listed product together with cloth, toilet paper, cotton wool or underwear only.

The privacy item (v248) combined washing and changing in one question. We classified code 0 as lacking privacy and code 1 as having privacy. Code 2 indicated absence from home throughout the period. We cross-classified product use and reported privacy into four mutually exclusive groups.

Our primary estimate was the percentage of all eligible women who either used no listed product or lacked privacy, including those who reported both, minus the percentage who used no listed product. Adding a criterion can only increase the percentage or leave it unchanged. The size of the increase, in percentage points, equals the weighted percentage who used a listed product and lacked privacy. To estimate product use among women lacking privacy, we divided that same weighted group total by the weighted total of women lacking privacy. We also estimated the percentages who met both criteria and who met exactly one.

### Statistical analysis

We used women’s sampling weights (v005 divided by 1,000,000), primary sampling units (v021) and strata (v022). We defined the eligible population and each state as domains of the full women’s survey sample [12]. Counts are unweighted unless otherwise indicated. For proportions and the conditional share, we used Taylor linearisation with 95% confidence intervals (CIs) based on 1.96 standard errors. We bounded intervals for proportions at 0% and 100%. The variance of the conditional share accounts for the covariance between its numerator and denominator. S1 Text gives the calculation.

For the primary paired difference, we used a rescaled cluster bootstrap [13]. Within each stratum containing m primary sampling units, we drew m − 1 units with replacement. We multiplied each unit’s sampling weights by its draw count and by m/(m − 1). We calculated both percentages on the same respondents with the same replicate weights, then subtracted them within each replicate. The 2.5th and 97.5th percentiles of 1,000 paired differences formed the 95% CI.

We repeated the privacy estimate among all respondents with a yes or no answer to the privacy question. We also standardised the component and combined estimates to the national age distribution of eligible women aged 15–19, 20–29, 30–39 and 40–49 years. We mapped direct estimates by state of residence when at least 25 respondents and two primary sampling units contributed and the design variance was finite and positive. State estimates were descriptive.

We report pointwise intervals without adjustment for multiple comparisons because we did not test differences between states.

S1 Text describes an exploratory survey-weighted logistic regression of disagreement between the two indicators and separate models for smoothing state estimates. We used R 4.6.1 with the survey package (version 4.5). S1 Code includes the scripts and identifies the archived analysis version. We followed the Strengthening the Reporting of Observational Studies in Epidemiology (STROBE) guidelines [14] (S1 Checklist).

### Ethics and consent

The ICF Institutional Review Board and the National Health Research Ethics Committee of Nigeria cleared the original NDHS methodology and instruments [10]. Interviewers sought verbal consent, recorded agreement or refusal and signed and dated the consent section of the women’s questionnaire [10, Appendix E].

With authorisation from The DHS Program, we accessed the de-identified women’s file for this study on 3 December 2026 and analysed it on 5 December 2026. The authors had no access to information that could identify individual participants during or after data collection. We used existing records without new recruitment, contact or data collection. We obtained no separate ethics review, waiver or exemption determination for this secondary analysis.

## Results

### Product use among women who lacked privacy

Of the 1,514 respondents who reported being unable to wash and change in privacy at home, 650 used at least one of the four listed products. They represented 40.0% of women who lacked privacy after survey weighting (95% CI 35.6–44.4%). The remaining 864 used none of the four products. Table 1 shows how these two groups fit into the full sample.

**Table 1.** Menstrual product use and reported privacy at home in Nigeria, 2024.

| **Product use and privacy** | **Women, n** | **Weighted %** | **95% CI, %** |
|---|---|---|---|
| No listed product, had privacy | 12,677 | 41.32 | 39.67–42.96 |
| Used a listed product, lacked privacy | 650 | 1.84 | 1.60–2.08 |
| No listed product, lacked privacy | 864 | 2.76 | 2.42–3.11 |
| Used a listed product, had privacy | 18,606 | 54.08 | 52.41–55.75 |

Counts are unweighted. Percentages and Taylor 95% confidence intervals (CIs) use all 32,797 eligible women as the denominator. The 40.0% in the text uses only women who lacked privacy. Listed products were reusable pads, disposable pads, tampons and menstrual cups. Each woman appears in one row.

### Survey participants and national estimates

Of 39,050 women interviewed, 6,013 had no responses to the material items. All 33,037 women who answered the materials question had complete responses. None reported both a material and nothing. Excluding 240 respondents who were away from home throughout their last period left 32,797 women from 1,380 primary sampling units. Their weighted mean age was 28.71 years (95% CI 28.58–28.85). Of these women, 16,135 lived in rural areas (49.33% after weighting, 95% CI 47.65–51.01%). S1 Data provides the sample characteristics and counts at each stage.

Across all eligible women, 13,541 used none of the four listed products (44.08%) and 1,514 lacked privacy at home (4.60%). The 864 who reported both accounted for 2.76% of eligible women. In total, 14,191 respondents met either criterion or both (45.92%, Table 2).

**Table 2.**
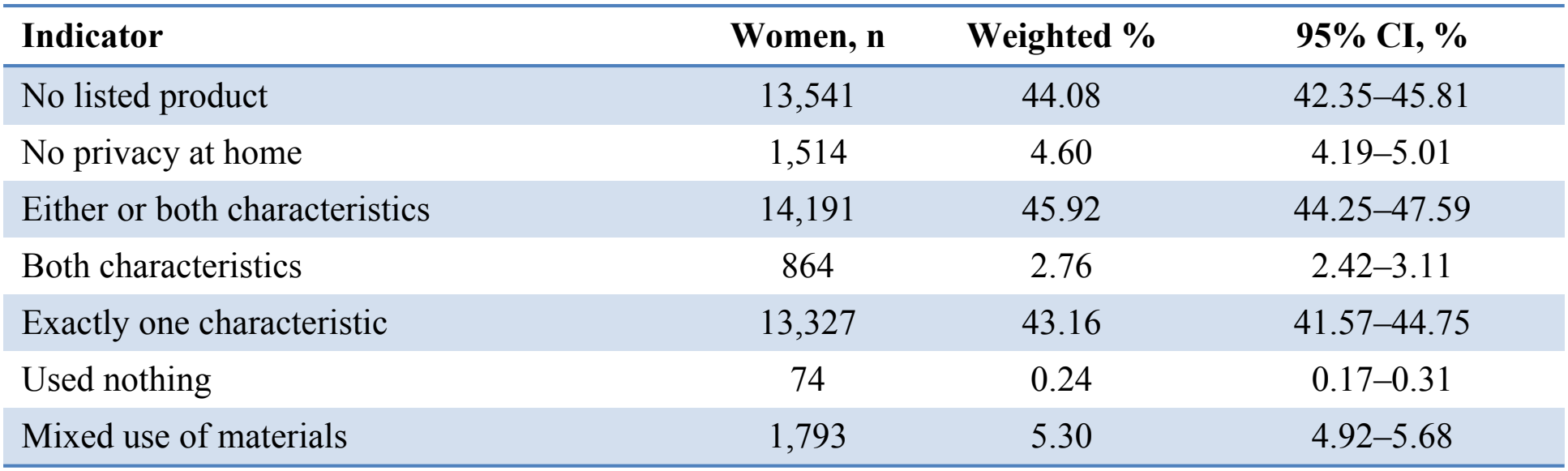
Menstrual material use and privacy among eligible women in Nigeria, 2024.

All rows use the same 32,797 respondents. Rows overlap. Counts are unweighted. The two criteria are non-use of any listed product and lack of privacy. Mixed use means using a listed product alongside cloth, toilet paper, cotton wool or underwear only. CIs use Taylor linearisation.

The primary paired increase from 44.08% to 45.92% was 1.84 percentage points (95% bootstrap CI 1.60–2.08). The increase came entirely from the 650 respondents who represented 40.0% of women without privacy. All 1,000 national replicates yielded finite estimates. The Taylor interval for the corresponding cell in Table 1 and the bootstrap interval for the difference agree after rounding.

The two criteria gave different classifications for 13,327 women (43.16%). Most of these women (12,677) reported having privacy and using no listed product. Only 74 of all 32,797 respondents reported using nothing. A total of 1,793 used a listed product alongside cloth, toilet paper, cotton wool or underwear only (5.30%).

The item-specific privacy analysis included the same 32,797 women and yielded the same prevalence of 4.60%. Using the eligible national sample as the age standard reproduced its crude national point estimates. S1 Data provides the age-standardised state estimates, paired contrasts and exploratory model results.

### Comparison with the official indicator

The NDHS report gives 95.4% for the ability to wash and change in privacy and 94.4% for having privacy and using a material it classes as appropriate [10, Table 16.12]. Our reconstruction reproduced both percentages at the published precision (S1 Data). The report includes cloth, toilet paper and cotton wool in addition to the four products. Material use is tabulated among women who menstruated in the last year (weighted denominator 32,773.39). Privacy and the combined measure are tabulated among those at home during the period (weighted denominator 32,551.12).

### Subnational patterns

Fig 1 shows the two criteria and their overlap across the 36 states and the FCT. In Kano, 47.25% used no listed product and 9.89% lacked privacy. In Kaduna, the corresponding percentages were 60.66% and 2.39%. Adding lack of privacy increased the estimate by 4.79 percentage points in Kano (80 of 1,463 respondents, 95% bootstrap CI 3.02–6.84) and 0.62 percentage points in Kaduna (5 of 1,149 respondents, 95% bootstrap CI 0.00–1.42). The small count in Kaduna limits precision.

**Fig 1.**
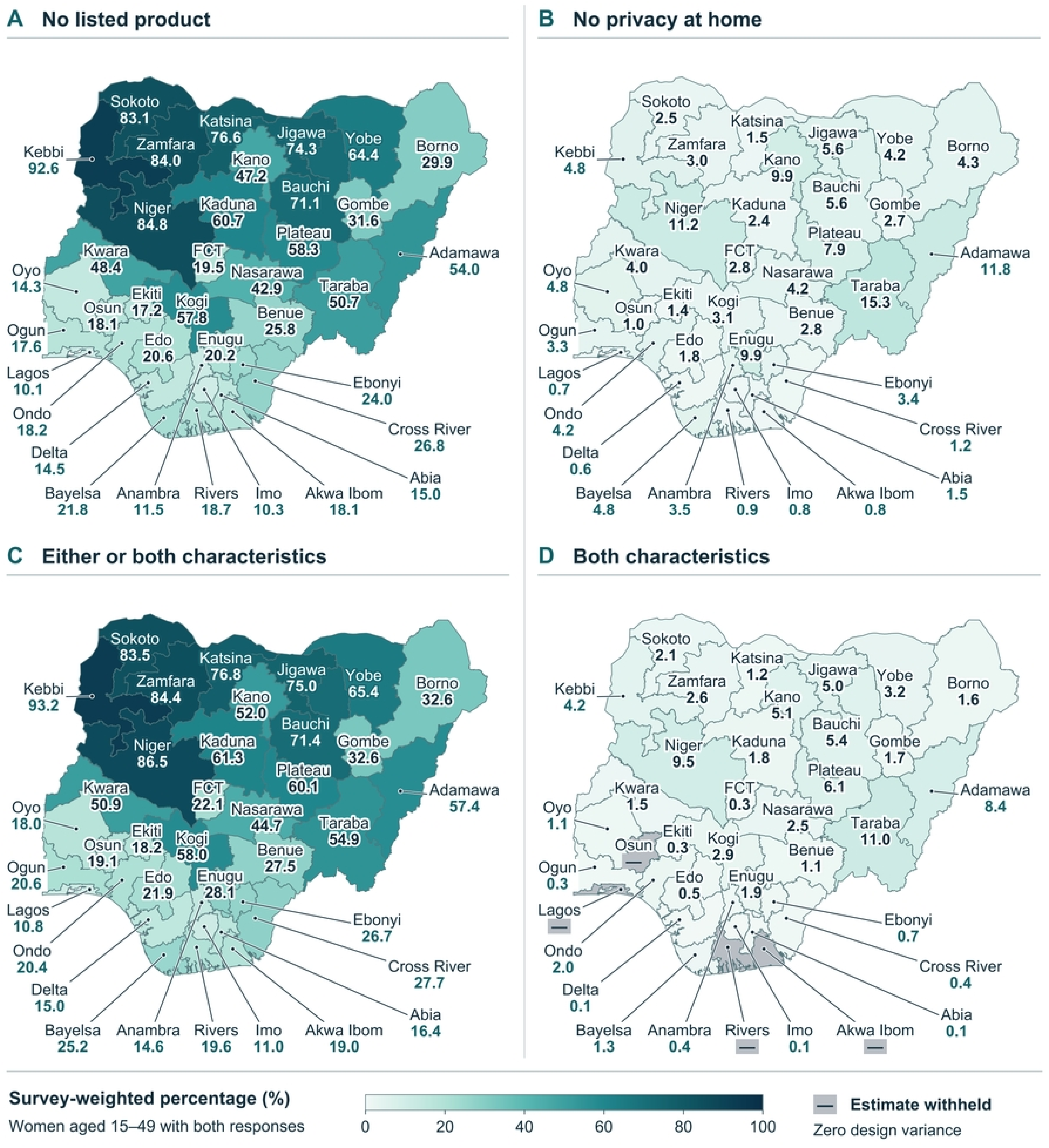
Menstrual product use and reported privacy at home across Nigeria, 2024. Panels show no listed product (A), lack of privacy to wash and change at home (B), either or both (C) and both (D). Labels give weighted percentages of women aged 15–49 with both responses in each state or the FCT on a common 0–100% scale. In D, eight estimates rely on one to three reports. One woman in each of Abia, Delta and Imo reported both (0.1% each), as did three in the FCT (0.3%, pointwise 95% CI 0.00– 0.78%). Grey dashes mark estimates withheld in Akwa Ibom, Lagos, Osun and Rivers because the design variance was zero. This does not establish zero population prevalence. Table S1 in S1 Text gives pointwise intervals. See the events column of definition_prevalence.csv in S1 Data for counts. OpenAI Codex assisted with the plotting code, and the authors checked the maps against the estimates. Data are from the 2024 NDHS [10] and boundaries from The DHS Program Spatial Data Repository, ICF International, under the Open Database License 1.0 [15].

## Discussion

Two in five women who lacked privacy to wash and change at home during their last period had used a listed product. Yet adding lack of privacy to product non-use raised the national estimate by only 1.84 percentage points. Only 4.60% of eligible women lacked privacy, and 60.0% of that group already met the non-use criterion. The remaining 40.0% account for the entire increase.

### What product and privacy measures can establish

More than two in five eligible women reported having privacy while using none of the four listed products. A woman who used cloth may have preferred it or had few alternatives. The survey recorded what she used during one period and cannot distinguish those explanations. Use of reusable materials varies between and within countries [16]. How women wash or dispose of materials depends in part on their surroundings and on social expectations [17]. A study of women working in Uganda measured laundering practices separately from the type of material used [18]. Similarly, our cross-classification describes two experiences and gives no basis for treating disagreement as an error in either answer.

The 2021 MICS already reported the overlap between appropriate materials and a private place at home [9]. Its material categories and its question about a private place differ from the NDHS items on specific materials and the ability to wash and change in privacy [10]. Comparing these percentages across years would conflate changes in measurement with changes in experience. The four groups in Table 1 show how use of the four named products relates to reported privacy within a single survey, including among women who lacked it.

Mensah and colleagues placed the same four products in their favourable category and cloth in their period-poverty category. They reported 51.3% period poverty, with 33,037 complete material records and a weighted analytic sample of 32,775 [11]. Their methods do not specify which category took priority for women who reported both cloth and a pad. We counted any listed product as use, including mixed use, and required a classified privacy response. Mixed use occurred in 5.30% of our sample after weighting. Without applying both algorithms to the same records, we cannot attribute the difference in estimates to coding, eligibility or weighting.

### Implications for menstrual health monitoring

Survey teams can tabulate the four groups from existing answers without asking respondents any additional questions. For programme staff, the table gives the percentage of eligible women who used a listed product during their last period and reported being unable to wash and change in privacy at home. In Kano, the percentage who used no listed product was lower than in Kaduna, yet adding privacy changed the estimate more. These examples illustrate why reporting both answers can help staff decide what to ask locally. The percentages cannot establish current possession, a reliable supply of products or the number of people who need a service.

Finding out why women lacked privacy requires time and resources. State reproductive health and water, sanitation and hygiene teams could work with women’s groups to design voluntary interviews about material preferences, cost, water, safety and places to change. Teams would need to budget for trained interviewers, private venues and participants’ time and travel. Recruitment through community organisations could reach women away from home during their last period. Research with girls younger than 15 would need age-appropriate recruitment, safeguards, assent and any required parental or guardian permission. Measures developed for schoolgirls and adult women in Uganda [19,20] could inform this work after local adaptation and testing.

### Strengths and limitations

Pairing answers from the same women allowed us to account for every respondent in the comparison. The analysis used a common denominator and incorporated stratification, clustering and weights. Reproducing the official national percentages provided a check on the survey routing and the interpretation of the questions.

If respondents were reluctant to mention a lack of privacy, we may have underestimated it. We cannot quantify that bias or determine the direction of recall errors about the last period. A single question covered washing and changing, so a negative answer cannot identify which activity posed a difficulty or why. A positive answer does not establish access to water, soap or safe disposal. The survey cannot describe changes between cycles, the condition or quantity of materials available, or privacy outside the home. Adolescent girls in West Africa have described worries about staining and embarrassment at school [21], experiences outside the scope of the home question.

The findings apply to women who answered both questions. We cannot extend them to girls younger than 15, women without material responses or those away from home throughout their last period. State estimates describe residence, can mask substantial local variation and are imprecise for rare combinations. The exploratory regression describes disagreement in either direction and cannot identify causes of disadvantage or establish that either criterion measures unmet need.

## Conclusions

Two in five women who lacked privacy to wash and change at home used a pad, tampon or menstrual cup during their last period. Adding lack of privacy to product non-use increased the national estimate by 1.84 percentage points. Reporting both questions together shows how often women used these products and still lacked privacy. Establishing whether they had the materials or facilities they wanted requires asking them directly.

## Data and code availability

We obtained the 2024 Nigeria DHS individual women’s recode (NGIR8BFL) with permission from The DHS Program. Its terms prohibit redistribution. Other researchers can register and request project approval through The DHS Program [22]. S1 Data contains the aggregate estimates and national bootstrap replicates. The analysis scripts are available at https://github.com/fowobajek/nigeria-menstrual-products-and-privacy (commit cad0216c5da6) [23]. S1 Code includes the analysis scripts, an aggregate check of both headline results and the revised plotting code used for Fig 1 and S1 Text. The DHS Program provides state boundaries [15].

## Author contributions

Olayemi Joshua Ibidoja and Kayode Raphael Fowobaje conceived the study. Samson Bamidele Olorunju and Kayode Raphael Fowobaje performed the formal analysis. Olayemi Joshua Ibidoja, Samson Bamidele Olorunju, Queen Desmond Atuzie and Gboyega Ajibola curated the data. Olayemi Joshua Ibidoja, Samson Bamidele Olorunju, Gboyega Ajibola and Kayode Raphael Fowobaje interpreted the results. Olayemi Joshua Ibidoja, Queen Desmond Atuzie and Kayode Raphael Fowobaje drafted the manuscript. All five authors reviewed, edited and approved it for submission.

## Acknowledgments

We thank the women who participated in the 2024 NDHS, the Nigerian survey teams and The DHS Program for making the data available for research.

## Supporting information captions

**S1 Text. Survey items, supplementary methods and state estimates**. Table S1 gives pointwise confidence intervals. Figures S1–S4 show the four panels of Fig 1 at full size.

**S1 Data. Aggregate estimates and denominators**. National and state estimates, event counts, paired contrasts, 1,000 national bootstrap replicates and exploratory model summaries.

**S1 Code. Analysis, verification and map scripts**. Instructions include a check of both headline estimates from S1 Data and a workflow for reproducing the maps.

**S1 Checklist. STROBE checklist for the cross-sectional study**.

## Notes

### Competing Interest Statement

The authors have declared no competing interest.

### Author Declarations

The ICF Institutional Review Board and the National Health Research Ethics Committee of Nigeria approved the methodology and instruments for the 2024 Nigeria Demographic and Health Survey. Interviewers obtained verbal informed consent from participants and documented their agreement on the survey questionnaire. The DHS Program authorised our use of the de-identified women’s survey data for this secondary analysis. We had no contact with participants and no access to information that could identify them during or after data collection. No separate ethics review, waiver or formal exemption determination was obtained for this secondary analysis.

